# A nationwide cross-sectional survey of operational structures, costs, and barriers in six municipal preventive services in Japan

**DOI:** 10.64898/2026.12.20.26371032

**Authors:** Hideki Mori, Kei Miyazaki, Kazuya Honda, Ayako Shibata, Masatsugu Sakata, Masaki Futamura, Yusuke Tsugawa, Kei Mukohara

## Abstract

**Background:** Japanese municipalities provide preventive services within statutory check-ups and their own programmes, but their organisation and reasons for provision are rarely described. The study group chose six municipally delivered services ranging from strongly recommended to doubtful in value: physician examination in statutory check-ups, community screening for sexually transmitted infections (STI), depression screening in children/adolescents and adults, lung cancer screening, and electrocardiography (ECG).

**Methods:** We surveyed all 1,718 Japanese municipalities in February–August 2026 (web or paper). We calculated municipality-count and population-weighted proportions, compared findings with US Preventive Services Task Force (USPSTF) grades, as a standard reference, and with Japanese clinical practice guidelines and programme standards, and compared respondents with non-respondents using standardised mean differences (SMD).

**Results:** Valid responses came from 211 municipalities (12.3%; 45 of 47 prefectures). Respondents resembled non-respondents (all |SMD| < 0.20). Of 78 municipalities describing referral after abnormal physician-examination findings, 21.8% did not track it; 17 with figures reported few referrals. Seventeen municipalities (8.1%) provided STI screening (USPSTF Grade A or B): all 15 cities with their own public health centre and 2 of 196 others. Among municipalities without it, 38.9% cited insufficient information on its value, 37.8% cost and 27.5% prefectural responsibility. Depression screening (Grade B from age 12) existed in 1.9% (children/adolescents) and 10.9% (adults), and 77.3% did not know whether schools screened pupils. For lung cancer screening, 95.7% offered chest radiography, 48.3% sputum cytology and 15.6% computed tomography (CT; Grade B for heavy smokers); 25 of 33 CT programmes selected examinees by age alone. In the Specific Health Check-up (ages 40–74), 60.2% performed ECG (Grade D in low-risk adults) for every examinee (median unit price 1,430 JPY).

**Conclusions:** Low municipal provision of STI and depression screening (Grade A or B) was associated with the allocation of responsibility between prefectures and municipalities, workforce and budget constraints, and the absence of national guidance or graded evidence, rather than rejection by municipalities. Universal ECG and other services of doubtful value remained in statutory packages, with little incentive to reassess them. They suggest a need for cross-jurisdictional coordination, national evidence grading and de-implementation alongside implementation support.

## Background

In Japan, employers provide annual health check-ups for their workers, and insurers provide the Specific Health Check-up (*Tokutei Kenshin*) for members aged 40–74 years.

Municipalities provide cancer screening and other programmes for residents [1–3]. Municipal programmes are a major route, particularly for residents not covered through an employer, such as self-employed, retired and older people. National law and guidelines define a core of these programmes, and each municipality decides whether to add others. Despite this role, how municipalities organise such services, what they cost and why they are or are not provided has rarely been described.

Whether a municipality provides a service depends on several conditions [4, 5]: how statute divides responsibility among the national government, prefectures, insurers and municipalities; whether contracted providers and specialist staff are available; how tests are bundled and priced within statutory check-up packages; and whether decision-makers can see graded evidence. In December 2025 the Ministry of Health, Labour and Welfare (MHLW) revised its cancer-screening guideline; from April 2026 the guideline no longer lists sputum cytology among the recommended lung cancer screening items [6, 7]. For fiscal year (FY) 2026 the ministry also invited municipalities to join a demonstration project of low-dose computed tomography (LDCT) screening for heavy smokers aged 50–74 years [7, 8]. Syphilis notifications remain high in Japan: 2,660–3,748 cases per quarter from mid-2025 to mid-2026 [9]. The US Preventive Services Task Force (USPSTF) gives depression screening in adolescents and adults a Grade B recommendation, provided that systems exist to confirm the diagnosis, treat and follow up [10, 11]. It grades resting electrocardiography (ECG) in asymptomatic adults at low cardiovascular risk D [12], yet ECG remains routine in many Japanese check-ups. To our knowledge, no study has assessed the cost or yield of the physician examination embedded in statutory check-ups, and randomised trials of general health checks have not reduced mortality [13].

We therefore surveyed municipalities in detail about six services: physician examination within statutory check-ups, community screening for sexually transmitted infections (STI), depression screening in children/adolescents and in adults, lung cancer screening including CT, and ECG. The Japan Preventive Services Task Force (JPPSTF) study group selected the six by consensus from services delivered through municipal channels. The set includes services with a USPSTF Grade A or B recommendation (STI and depression screening) and services graded D by the USPSTF or no longer recommended in Japan (resting ECG, sputum cytology). It also includes a service whose national scope is being redefined (CT-based lung cancer screening) and a statutory component whose yield is undocumented (the physician examination). Practice may therefore diverge from graded evidence in either direction. We aimed to describe (i) implementation status and eligibility criteria, (ii) operational structures and providers, (iii) costs and volumes, and (iv) the barriers perceived by implementing and non-implementing municipalities. We then interpreted these findings against USPSTF recommendations and current Japanese clinical practice guidelines and national programme standards.

## Methods

### Study design and reporting

We conducted a descriptive cross-sectional study using a questionnaire sent to all municipalities in Japan. Reporting follows the STROBE statement for cross-sectional studies and the Checklist for Reporting Results of Internet E-Surveys (CHERRIES) [14, 15]. This was the second nationwide survey under the JPPSTF project. The 2025 survey covered all 1,741 municipalities, including the 23 special wards of Tokyo, and described whether they implemented a broad range of non-mandatory preventive programmes (467 valid responses; 26.8%) [16]. The present survey used a new questionnaire to examine six services in detail.

### Study population

The target population was all 1,718 cities, towns and villages in Japan. We excluded the administrative wards of designated cities, which are internal subdivisions rather than local governments. We also did not include the 23 special wards of Tokyo, because public health centre functions there are divided between the metropolitan government and the wards and are not comparable with those of other municipalities. The survey was a census. We analysed every municipality that returned a questionnaire, excluding pre-launch test entries by study-team members and keeping only the latest of duplicate submissions.

### Data collection

A survey contractor (Knowledge Dataservice Co., Ltd., Kyoto, Japan) handled distribution and response management. Between late February and early March 2026, we invited 445 municipalities by e-mail, where an address of the responsible division was available, and the other 1,273 by postcard. The postcard carried a QR code and password for a web page offering the web form (Google Forms, with adaptive branching) and PDF or Word versions for return by post or e-mail. The questionnaire gave a deadline of 30 April 2026. We reminded non-responding municipalities twice, in May and June 2026, and included responses received up to early August 2026.

Participation was voluntary and unpaid, and respondents were offered a summary of the results. We managed responses by municipality name and password to prevent duplicate registration and did not use cookie- or IP-based checks. Most web items were mandatory. Numerical items were free-text fields, because municipal accounting practices vary. We asked respondents to report figures for the most recent fiscal year available, predominantly FY2025 (April 2025 to March 2026).

### Survey instrument

The authors developed the questionnaire in Japanese and piloted it with study-team members. Its six sections covered the physician examination in statutory check-ups (A); community STI screening for HIV, syphilis, chlamydia and gonorrhoea, excluding antenatal testing (B); depression screening in children/adolescents (C) and in adults (D), excluding perinatal screening; lung cancer screening, including CT-based screening and its eligibility (E); and ECG in young-adult check-ups (<40 years), the Specific Health Check-up (40–74 years) and check-ups for people aged 75 years and older (F). Each section asked about implementation or policy, delivery, volumes and costs, perceived issues, and reasons for non-implementation. Section C also asked about awareness of school-based screening, and Section E about reference guidelines. Municipalities provide the Specific Health Check-up as insurers of National Health Insurance, and the check-up for people aged 75 years and older on behalf of the prefectural wide-area unions. Additional file 1 gives an English translation.

### Variable definitions and benchmarks

We defined implementation as municipal provision or subsidisation of the service, as reported by the responding division, whether or not eligibility criteria matched external recommendations. For CT-based lung cancer screening the gate question was the primary definition; it disagreed with the modality list for seven municipalities (six classified as implementers, one as a non-implementer). We classified ECG policy hierarchically from multiple-choice answers: universal (all examinees), universal at mass screening only, criteria-based (age or history, including the detailed-item criteria of the national check-up programme [17]), physician judgement only, on examinee request, or not provided/unknown. We identified cities operating their own public health centre from national listings.

We benchmarked each domain against the USPSTF recommendation in force in September 2026 [10–12, 18–21]. For lung cancer screening we also used the 2025 evidence-based clinical practice guideline of the National Cancer Center (NCC) and the revised MHLW guideline [6, 22]. The Japanese reference documents thus comprised a clinical practice guideline, national programme guidelines and notifications, and the statutes that allocate responsibility (Table 2). We used USPSTF grades as a transparent external reference, not as recommendations that transfer directly to Japan [23].

**Table 1.**
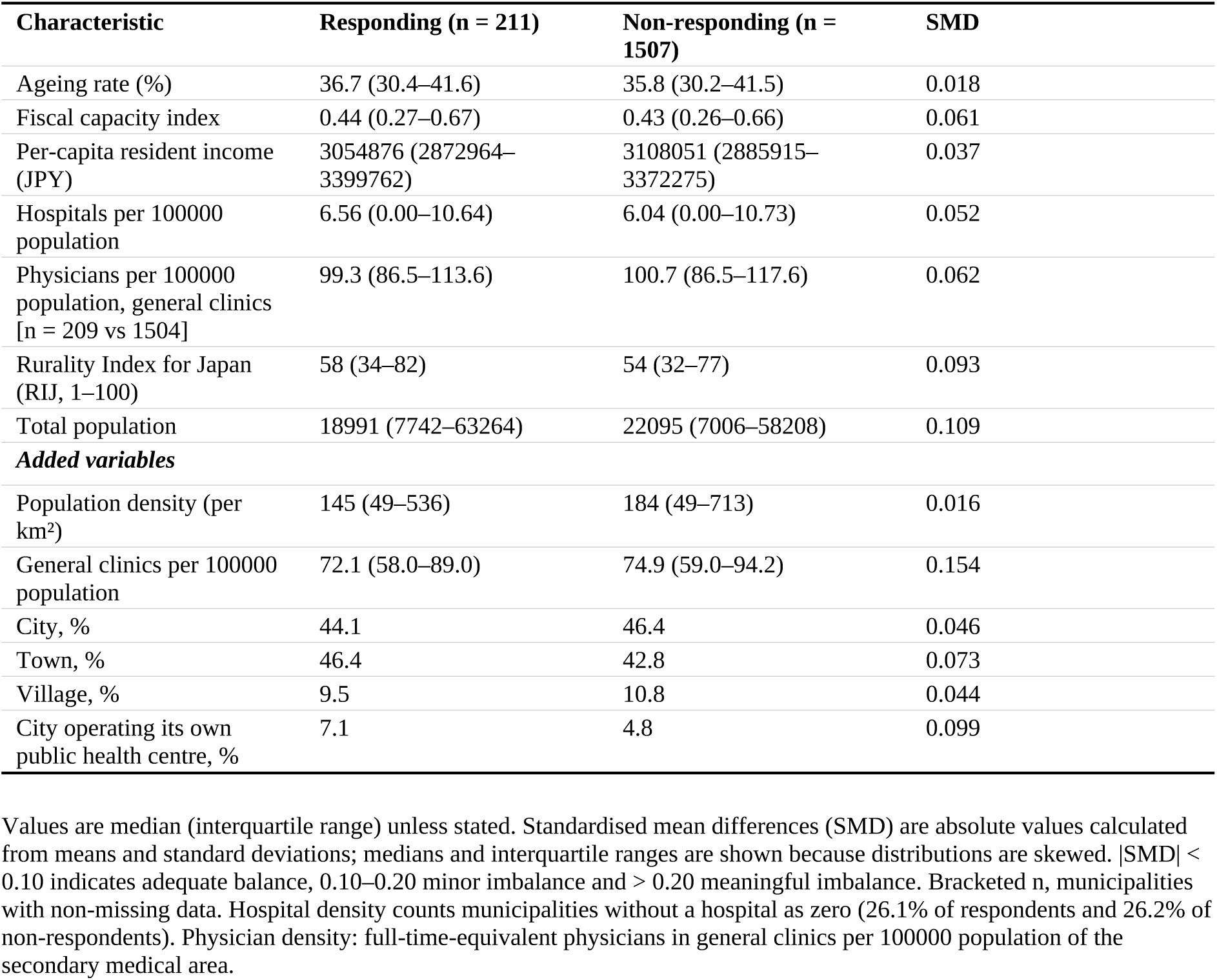
Characteristics of responding and non-responding municipalities and standardised mean differences.

| **Characteristic** | **Responding (n = 211)** | **Non-responding (n = 1507)** | **SMD** |
|---|---|---|---|
| Ageing rate (%) | 36.7 (30.4–41.6) | 35.8 (30.2–41.5) | 0.018 |
| Fiscal capacity index | 0.44 (0.27–0.67) | 0.43 (0.26–0.66) | 0.061 |
| Per-capita resident income (JPY) | 3054876 (2872964–3399762) | 3108051 (2885915–3372275) | 0.037 |
| Hospitals per 100000 population | 6.56 (0.00–10.64) | 6.04 (0.00–10.73) | 0.052 |
| Physicians per 100000 population, general clinics [n = 209 vs 1504] | 99.3 (86.5–113.6) | 100.7 (86.5–117.6) | 0.062 |
| Rurality Index for Japan (RIJ, 1–100) | 58 (34–82) | 54 (32–77) | 0.093 |
| Total population | 18991 (7742–63264) | 22095 (7006–58208) | 0.109 |
| ***Added variables*** |  |  |  |
| Population density (per km<sup>2</sup>) | 145 (49–536) | 184 (49–713) | 0.016 |
| General clinics per 100000 population | 72.1 (58.0–89.0) | 74.9 (59.0–94.2) | 0.154 |
| City, % | 44.1 | 46.4 | 0.046 |
| Town, % | 46.4 | 42.8 | 0.073 |
| Village, % | 9.5 | 10.8 | 0.044 |
| City operating its own public health centre, % | 7.1 | 4.8 | 0.099 |

Values are median (interquartile range) unless stated. Standardised mean differences (SMD) are absolute values calculated from means and standard deviations; medians and interquartile ranges are shown because distributions are skewed. |SMD| < 0.10 indicates adequate balance, 0.10–0.20 minor imbalance and > 0.20 meaningful imbalance. Bracketed n, municipalities with non-missing data. Hospital density counts municipalities without a hospital as zero (26.1% of respondents and 26.2% of non-respondents). Physician density: full-time-equivalent physicians in general clinics per 100000 population of the secondary medical area.

**Table 2.**
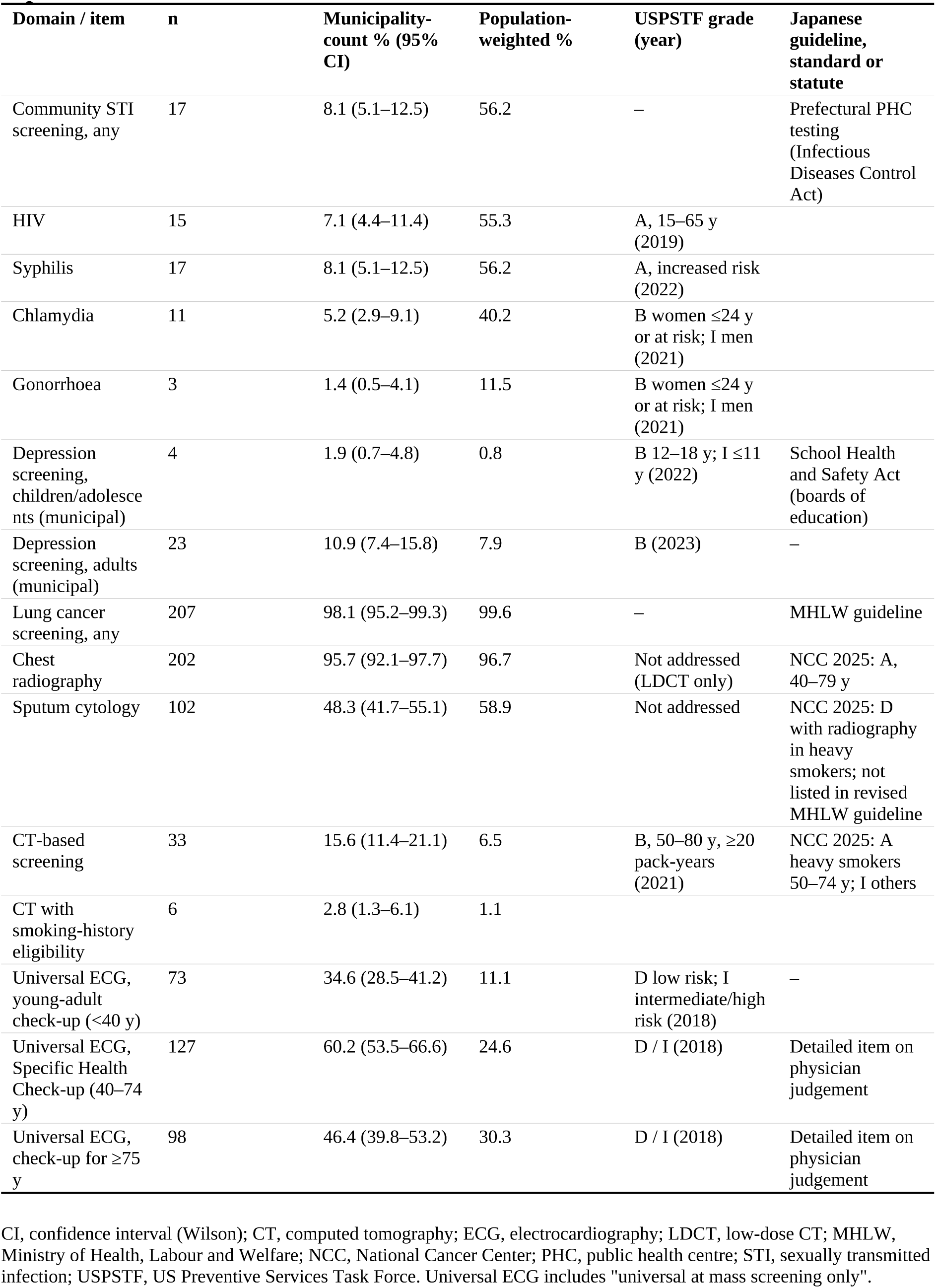
Implementation of six domains in 211 municipalities, with USPSTF grades and Japanese reference standards.

### Municipal characteristics and non-response

We took municipality type (city, town or village) from the study master list and municipal characteristics from public statistics: population and ageing rate (proportion aged 65 years or older; Basic Resident Register, 1 January 2025), area (Geospatial Information Authority of Japan), fiscal capacity index (FY2023) and per-capita resident income (FY2024) (Ministry of Internal Affairs and Communications), hospitals and general clinics (2023 Survey of Medical Institutions) and the Rurality Index for Japan (RIJ) [24]. Physician density was the number of full-time-equivalent physicians in general clinics per 100,000 population of the secondary medical area, assigned to each municipality (population-weighted mean of the wards for designated cities).

We compared responding and non-responding municipalities on these characteristics, adding population density, general clinics per 100,000 population, municipality type and public-health-centre status because they bear on the survey topics. We present medians and interquartile ranges (IQR) because distributions were skewed, but calculated standardised mean differences (SMD) from means and standard deviations and report absolute values; | SMD| < 0.10 indicated adequate balance, 0.10–0.20 minor imbalance and > 0.20 meaningful imbalance [25]. We calculated prefecture-level and regional response rates with Wilson 95% confidence intervals and tested between-prefecture heterogeneity with a chi-square test and, because many expected counts were below five, a Monte Carlo permutation test (20,000 permutations). We did not weight or adjust for non-response, because the mechanism cannot be established from observed covariates and the aim was descriptive.

### Data management and analysis

We exported web responses to a spreadsheet, and the study team entered paper responses. We standardised prefecture and municipality names and linked them to the master list (all 211 matched). We converted multiple-choice items to binary indicators. We tabulated free-text “other” answers. Where we categorised them (referral after abnormal physical findings), we coded them with keyword rules that the first author checked against the original text; we kept residual text verbatim. Rule-based algorithms parsed numerical free text (costs, volumes, fiscal years), including Japanese numerals, multipliers and ranges (midpoint used); we checked every parsed value against the original text and flagged ambiguous values. Items that were mandatory in the web form but not applicable to the respondent, such as reasons for not providing CT among CT implementers, were set to missing.

The analyses were descriptive. We calculated proportions on a municipality-count basis with Wilson 95% confidence intervals, and on a population-weighted basis (the share of the responding-municipality population living in implementing municipalities). We summarised continuous variables as medians and IQR. Exploratory comparisons across municipality type used chi-square or Fisher’s exact tests, with unadjusted P values interpreted cautiously. We did not impute missing responses and report denominators for every estimate. Analyses used Python 3.13 (pandas 3.0, SciPy 1.18, matplotlib 3.11). We archived the raw data, code and outputs so that every table and figure can be regenerated; the code is available from the corresponding author.

### Use of generative artificial intelligence

The authors designed the study, the questionnaire and the analysis plan. Claude (Anthropic; Claude Sonnet 5.5, Claude Fable 5.2 and Claude Opus 5.5) was used under the authors’ direction to assist with writing data-cleaning and analysis code, proofreading the manuscript, and checking references. It is not an author and did not generate or modify the survey data. The authors reviewed all code and text, verified the results and references against their sources, and take full responsibility for the content.

### Respondent municipalities and non-response

Of 218 submissions, we excluded two pre-launch test entries and five duplicates. The remaining 211 municipalities (response rate 12.3%, 95% CI 10.8–13.9) came from 45 of 47 prefectures. Respondents comprised 93 cities (44.1%), 98 towns (46.4%) and 20 villages (9.5%); 68 (32.2%) had fewer than 10,000 residents, 107 (50.7%) 10,000–99,999, 33 (15.6%) 100,000–999,999 and 3 (1.4%) 1,000,000 or more (Additional file 2: Table S1). Together they accounted for 18.3 million residents (14.7% of the national population). Fifteen respondents (7.1%) operated their own public health centre.

Prefecture-level response rates ranged from 0% (Saga and Oita) to 23.8% (Nagasaki), and regional rates from 6.3% (Shikoku) to 15.9% (Tohoku) (Additional file 2: Tables S2 and S3). Heterogeneity between prefectures was within chance variation (chi-square 42.8, df 46, P = 0.61; Monte Carlo P = 0.60).

Table 1 compares respondents (n = 211) with non-respondents (n = 1,507). Ageing rate (36.7% vs 35.8%), fiscal capacity index (0.44 vs 0.43), per-capita resident income (3,054,876 vs 3,108,051 JPY), hospital density, physician density and RIJ (58 vs 54) were adequately balanced (|SMD| < 0.10). Total population showed a minor imbalance (SMD 0.109). The median was lower among respondents (18,991 vs 22,095), but the mean was higher because 3 of the 11 municipalities with 1,000,000 or more residents responded. Among the added variables, general clinics per 100,000 population showed a minor imbalance (72.1 vs 74.9; SMD 0.154). The proportion of cities with their own public health centre was 7.1% vs 4.8% (SMD 0.099). Response rates were similar across the other population bands (11.6–13.5%). No characteristic showed a meaningful imbalance (|SMD| > 0.20).

### Implementation across the six domains

Table 2 and Figure 1 summarise implementation by domain against USPSTF and Japanese benchmarks. Seventeen municipalities (8.1%, 95% CI 5.1–12.5) provided community STI screening. Because these were mostly large cities, they covered 56.2% of the responding-municipality population. Municipal depression screening programmes existed in 4 municipalities (1.9%) for children/adolescents and 23 (10.9%) for adults. Lung cancer screening was nearly universal (98.1%): 95.7% of municipalities offered chest radiography, 48.3% sputum cytology and 15.6% CT-based screening (6.5% population-weighted). Universal ECG was the policy of 34.6%, 60.2% and 46.4% of municipalities in young-adult, Specific Health and ≥75-year check-ups, but population-weighted proportions were much lower (11.1%, 24.6% and 30.3%), indicating concentration in smaller municipalities. Implementation by municipality type, population size and public-health-centre status is shown in Additional file 2 (Table S4).

**Figure 1.**
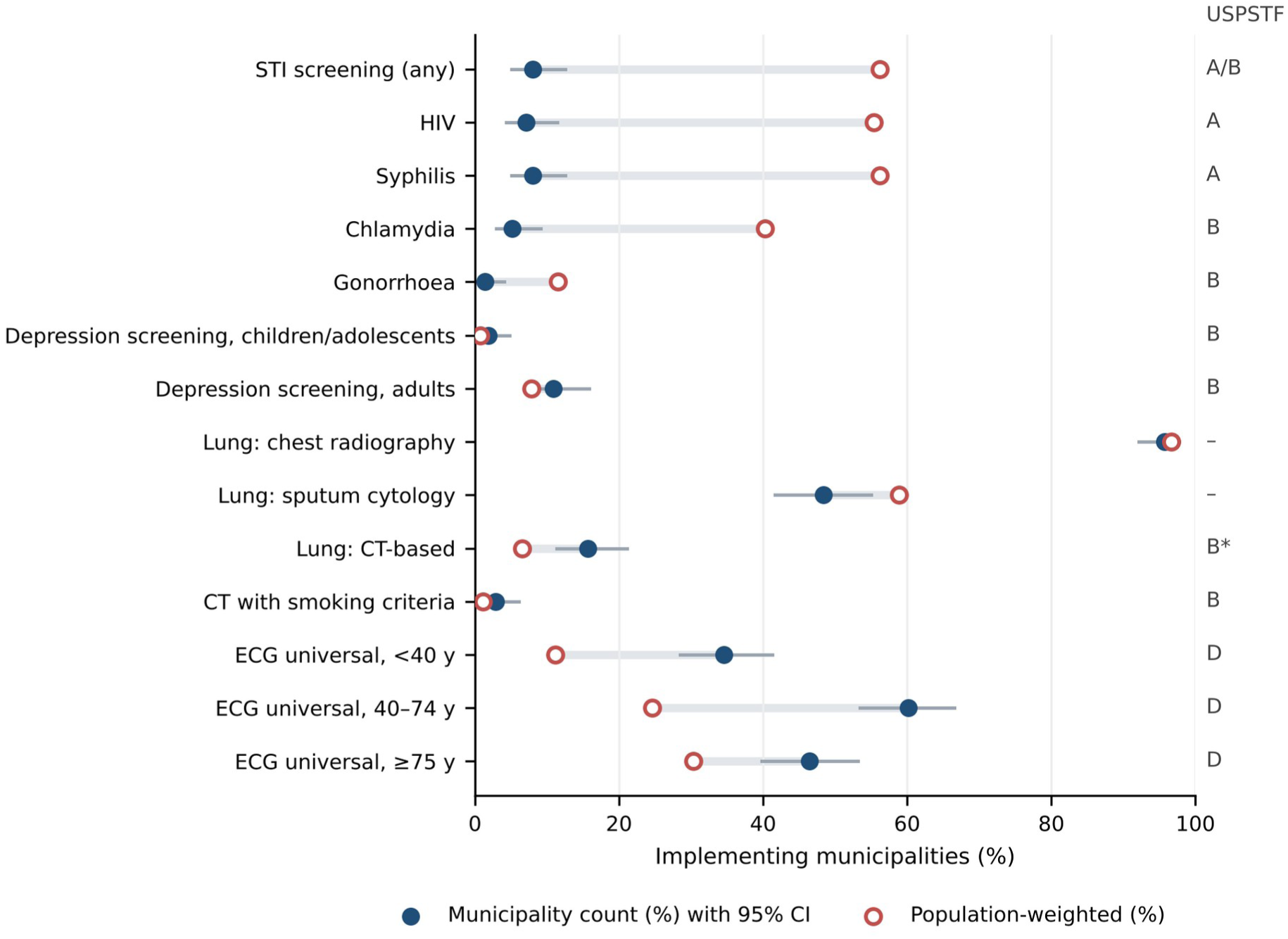
Implementation of six preventive service domains in 211 municipalities. Closed circles, municipality-count proportions with Wilson 95% confidence intervals; open circles, population-weighted proportions; labels, USPSTF grades. B*, Grade B applies to LDCT in adults aged 50–80 years with at least 20 pack-years who currently smoke or quit within 15 years.

### Physician examination in statutory check-ups

Only 29 municipalities (13.7%) held a separate cost figure for the physician’s examination. Ninety-four (44.5%) held only an approximate figure for the whole check-up, and 88 (41.7%) answered that they held none (Additional file 2: Table S5). Among municipalities reporting a per-examinee cost, the median was 2,880 JPY (IQR 1,248–3,315; n = 24) where the physician component was itemised. Where only the whole check-up figure was held, the median was 5,860 JPY (IQR 2,910–8,500; n = 53). Reported physician fees had medians of 37,500 JPY per half-day session (n = 10) and 76,500 JPY per full day (n = 6). Half of the municipalities (50.7%) reported no particular non-cost issue. The rest cited variation in examination quality (16.6%), difficulty securing physicians (14.7%) or contracted institutions (13.3%), administrative burden (13.3%) and time burden (11.8%). Of 78 free-text answers on referral after abnormal physical findings, 21.8% said the frequency was not ascertained or was left to contractors. A further 16.7% said referral was rare or never occurred, and 14.1% said it depended entirely on the examining physician. Seventeen municipalities gave figures, all low (for example, 1 referral among 2,171 examinees).

### Community STI screening

All 15 cities operating their own public health centre provided STI screening, compared with 2 of 196 other municipalities (1.0%), both for syphilis only (Additional file 2: Table S6). All 17 covered syphilis, 15 HIV, 11 chlamydia and 3 gonorrhoea. HIV testing was usually provided at the public health centre, anonymously, on self-referral and free of charge (13–14 of 15 programmes); two programmes offered postal self-sampling kits (Additional file 2: Table S6). Implementers most often reported difficulty reaching the target population (58.8%), providing multilingual support (47.1%) and offering evening or weekend sessions (47.1%).

Among 193 non-implementers that answered, the commonest reasons were insufficient information on the value or necessity of screening (38.9%), financial burden (37.8%), difficulty building an operational structure (36.3%) and difficulty securing testing laboratories or contractors (35.8%). A further 27.5% wrote that STI testing was the responsibility of the prefecture or its public health centre under the Infectious Diseases Control Act (Figure 2). Stigma was cited by 11.4%. Of 194 non-implementers with a valid answer, 156 (80.4%) had never considered implementation, 37 (19.1%) did not know, and one had considered it.

**Figure 2.**
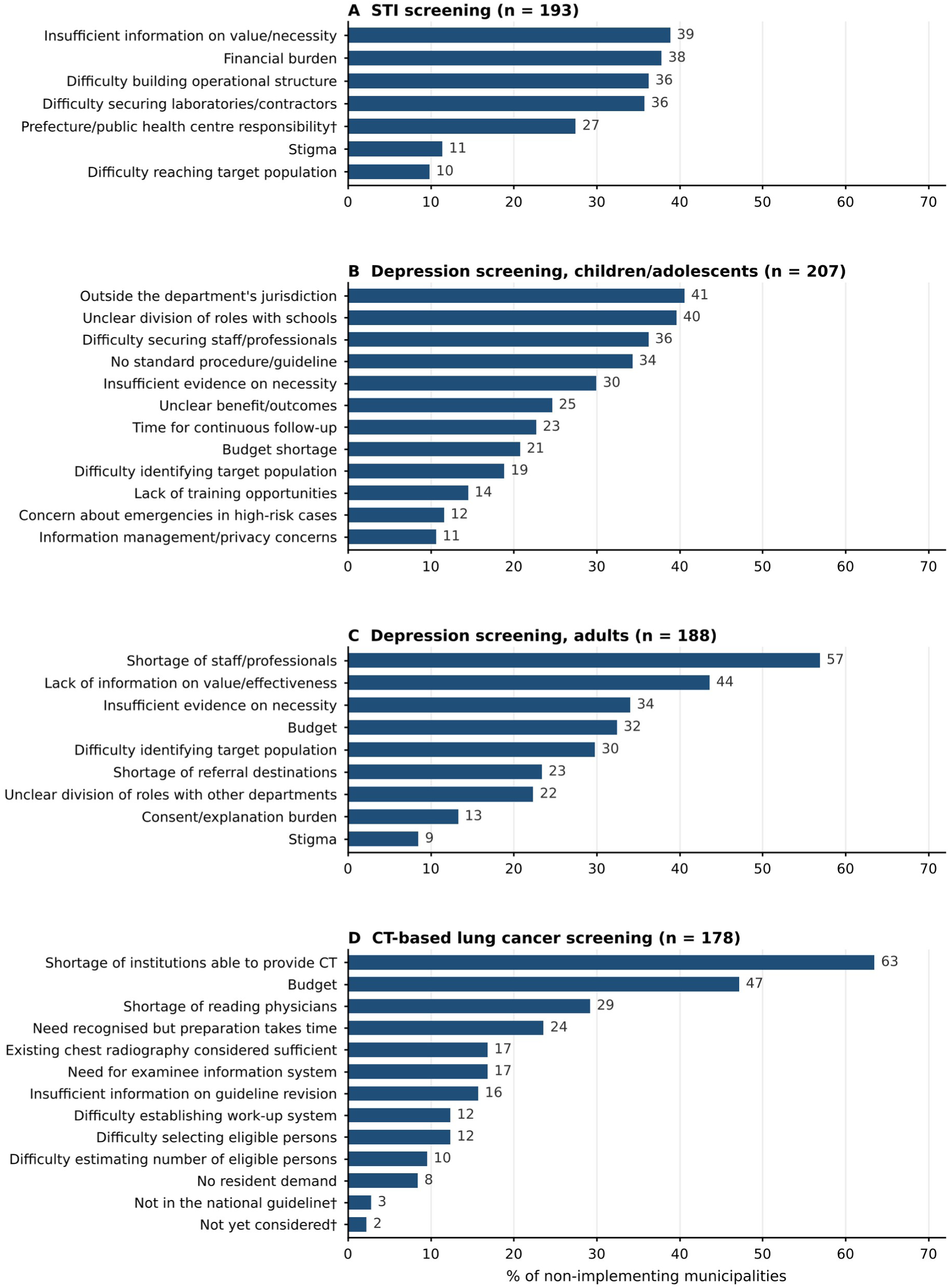
Reasons for non-implementation reported by municipalities, by domain. Panels: community STI screening; depression screening in children/adolescents and in adults; CT-based lung cancer screening. Multiple answers were allowed. Categories marked † were coded from free text and were not offered as options, so their frequencies are likely to be underestimates.

### Depression screening in children/adolescents and adults

Four municipalities ran a programme for children/adolescents. Three screened universally and one on referral; two used paper questionnaires, one an online questionnaire and one interviews. Providers were municipal public health nurses or school counsellors, and none named a validated depression instrument. Among all 211 municipalities, 163 (77.3%) did not know whether schools in their area screened pupils, 32 (15.2%) knew that schools did not, 15 (7.1%) knew that they did, and 1 (0.5%) knew that screening was planned (Additional file 2: Table S7). Non-implementers’ leading reasons were: the matter lay outside the department’s jurisdiction (40.6%), the division of roles with schools was unclear (39.6%), staff were short (36.2%), no standard procedure existed (34.3%) and evidence of necessity was insufficient (30.0%). Of these, 51.2% had no plan to implement.

Municipal public health nurses ran 87.0% of the 23 adult programmes, 87.0% used paper questionnaires, and delivery was with health check-ups, annual or as needed. Specific age groups were the usual target (43.5%), typically older adults recruited through care-prevention programmes; only 30.4% covered all adult residents. Ten programmes named an instrument, most often the depression items of the Kihon Checklist used in care prevention, the Patient Health Questionnaire-9 (PHQ-9) or the Self-rating Depression Scale (SDS) (Additional file 2: Table S7). Follow-up relied on monitoring by municipal staff (65.2%) and community comprehensive support centres (56.5%); 21.7% had a referral pathway to psychiatric care. Implementers cited shortage of staff or professionals (43.5%), difficulty engaging the target population (34.8%) and inadequate support systems for high-risk cases (30.4%). Among 188 non-implementers, staff shortage (56.9%), lack of information on effectiveness (43.6%), insufficient evidence of necessity (34.0%), budget (32.4%) and difficulty identifying the target population (29.8%) were the commonest reasons. Of these, 51.1% had no plan to implement.

### Lung cancer screening

Of 207 municipalities providing lung cancer screening, 97.6% used chest radiography, 49.3% sputum cytology and 13.5% listed CT. The commonest packages were radiography plus sputum cytology (44.0%) and radiography alone (42.0%) (Additional file 2: Table S8). Municipalities named the MHLW guideline (85.0%), the NCC evidence-based guideline (43.5%) and the Japan Lung Cancer Society guideline (22.7%) as their reference; 5.3% used none.

Thirty-three municipalities (15.6%) provided CT-based screening: 11.8% of cities, 16.3% of towns and 30.0% of villages. They clustered in Nagano (9), Miyazaki (4), and Hokkaido, Miyagi and Aichi (3 each). Twenty-five programmes (75.8%) selected examinees by age alone and 6 (18.2%) used smoking history. Implementers reported high cost (63.6%) and difficulty ascertaining smoking history (27.3%).

Among 178 non-implementers with valid answers, the reasons were a shortage of institutions able to provide CT screening (63.5%), budget (47.2%), a shortage of reading physicians (29.2%), the need for preparation time (23.6%), the view that radiography was sufficient (16.9%), the need for an information system for examinees (16.9%) and insufficient information on the guideline revision (15.7%). Several municipalities wrote that CT was not yet in the national guideline (Figure 2).

### Electrocardiography

In the Specific Health Check-up, universal ECG was the commonest policy (56.9% universal plus 3.3% universal at mass screening only), followed by physician judgement (25.1%) and criteria-based provision (10.9%) (Figure 3; Additional file 2: Table S9). In check-ups for people aged 75 years and older, 44.5% of municipalities provided ECG universally (46.4% including universal provision at mass screening only) and 27.5% on physician judgement. A further 10.9% did not provide it or did not know. In young-adult check-ups, 34.1% provided ECG universally (34.6% including mass screening only) and 34.1% did not provide it. Universal provision in the Specific Health Check-up was more frequent in towns (72.4%) and villages (70.0%) than in cities (45.2%; P < 0.001). The same pattern held for people aged 75 years and older (54.1% and 60.0% vs 35.5%; P = 0.016).

**Figure 3.**
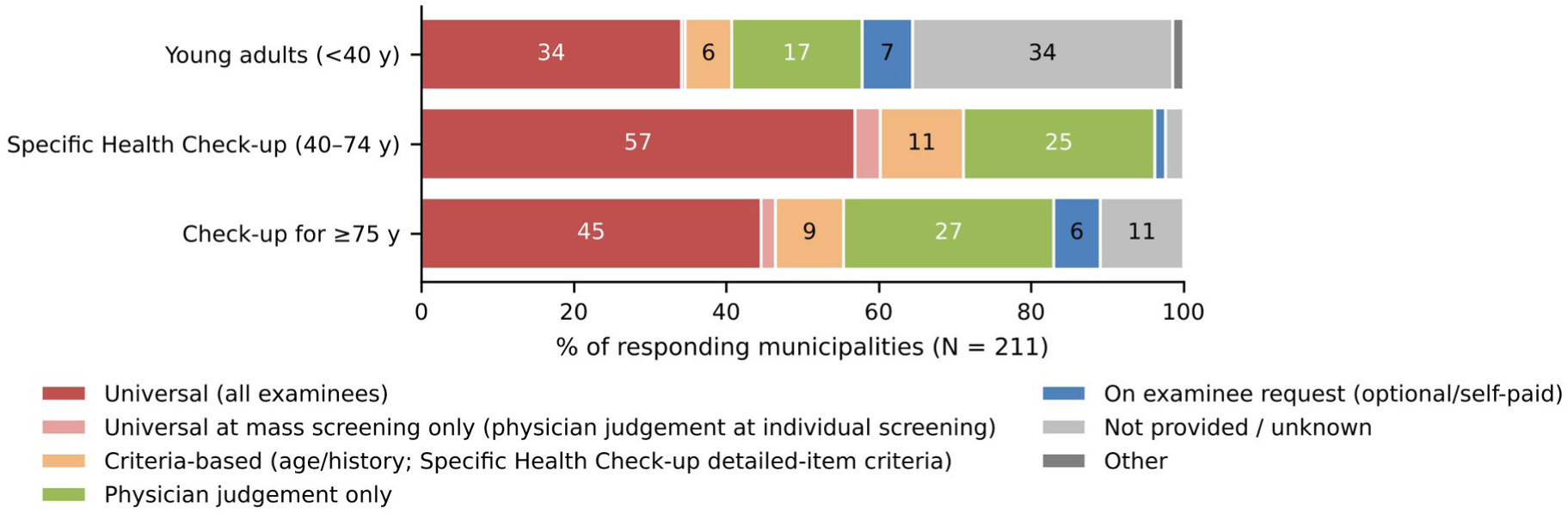
Electrocardiography policy by check-up stratum (N = 211). Policy was classified hierarchically from multiple-choice responses.

The 211 respondents together reported about 652,000 ECGs per year (Additional file 2: Table S9). Unit prices were similar across municipalities (pooled median 1,430 JPY; IQR 1,297– 1,600; range 0–2,200; n = 248 reports). Most municipalities providing ECG perceived no burden (84.9%, 88.2% and 90.2% for the young-adult, 40–74 and ≥75-year check-ups, among those answering). The burdens named were contract price or coordination (1.2–12.2%) and administrative or reading workload (2.2–8.1%).

## Discussion

### Main findings

Three patterns stand out from this description of how six preventive services are organised, paid for and constrained in Japanese municipalities. First, municipal provision of several USPSTF Grade A or B services followed administrative structures rather than municipal judgements about the evidence. STI screening depended on whether a city operated its own public health centre, and health departments knew little about depression screening of children and adolescents or about what schools were doing. Non-implementers often cited lack of information on effectiveness or the absence of a standard procedure, whereas 85% of lung cancer programmes named the MHLW guideline as their reference. Municipalities appear to wait for national guidance rather than grade evidence themselves. Second, where adult depression screening existed, public health nurses had attached it to care-prevention activities for older adults, and staff shortage was the main barrier. Budget was cited by a third to a half of non-implementers in three of the four domains, but never as the leading reason. Third, components of questionable value remained within statutory check-up packages: universal ECG irrespective of the national risk criteria, sputum cytology, age-only CT screening, and a physician examination with a very low referral yield where quantified.

### Jurisdictional boundaries between prefectures, municipalities and schools

Under the national guideline for HIV prevention, public health centres provide HIV testing and counselling and are encouraged to offer testing for other sexually transmitted infections at the same time [26, 27]. Prefectures operate most centres; designated, core and some other cities operate their own. Municipal provision in our data followed this boundary almost exactly. Low municipal uptake of syphilis and chlamydia screening therefore reflects, at least in part, a division of labour rather than rejection of the evidence. For residents, however, access depends on the reach of prefectural centres, which a survey of municipalities cannot measure. Implementers themselves reported difficulty reaching target populations and offering evening, weekend or multilingual services, and four in five non-implementers had never considered STI screening. Postal self-sampling, offered by only two programmes, might help extend prefectural services to smaller municipalities while syphilis notifications remain high. A scoping review, largely of UK services, found that online postal testing was used mainly by asymptomatic white women over 20 years of age from less deprived areas [28]. Equity effects would therefore need monitoring.

A second boundary separates municipal health departments from boards of education. Screening of pupils falls under the School Health and Safety Act. The national plan of June 2023 promotes early identification of suicide risk in schools, including through one-device-per-pupil systems [29]. Whether school-based screening meets the USPSTF’s Grade B conditions of validated instruments and adequate systems for diagnosis and treatment [10] needs a survey of boards of education. Our data show only that no municipality described a pathway from school identification to community mental-health services, and that the leading barriers were jurisdictional rather than evidential.

### Adult depression screening: capacity rather than conviction

The USPSTF recommends screening adults for depression when adequate systems ensure diagnosis, treatment and follow-up [11]. Municipalities that screened did so mainly within care-prevention frameworks for older adults, using the depression items of the Kihon Checklist [30] or other instruments, and relied on public health nurses for follow-up; only a fifth had a formal referral pathway to psychiatric care. Non-implementers cited staff shortage far more often than doubts about evidence, so low uptake may reflect workforce and referral capacity more than disagreement with the recommendation. A brief validated instrument, such as the PHQ-2 or PHQ-9, could be added to questionnaires already used in the Specific Health Check-up.

### Lung cancer screening in transition

The survey captured practice at the point of guideline change. The NCC 2025 guideline grades chest radiography with sputum cytology in heavy smokers D, and the revised MHLW guideline no longer lists sputum cytology [6, 22]. In FY2025, before the revision took effect, half of the municipalities provided it, a baseline against which de-implementation can be measured. Because 85% named the MHLW guideline as their reference, de-implementation may follow the national directive.

CT-based screening shows implementation running ahead of, and away from, the evidence. Three-quarters of the 33 programmes selected examinees by age alone, although the NCC guideline grades LDCT in non-heavy smokers I (insufficient evidence) and does not recommend it for population-based screening [22], and the USPSTF requires a smoking history [21]. These programmes were concentrated in small towns and villages, and implementers named ascertainment of smoking history as a difficulty. Nine of the ten respondents in Nagano used CT. That prefecture hosted one of the first population-based spiral CT screening projects in the 1990s [31], so adoption there may reflect a provider-led regional history rather than municipal appraisal of the evidence. The barriers reported by non-implementers (shortage of providers and reading physicians, budget and preparation time) are the resources that national adoption of LDCT for heavy smokers would require [7, 8].

### Low-value components embedded in statutory check-ups

The USPSTF grades resting ECG D in asymptomatic adults at low risk, citing lack of benefit and the harms of downstream testing [12]. In Japan, ECG is a “detailed item” of the Specific Health Check-up, performed on physician judgement when set criteria are met, such as blood pressure of 140/90 mmHg or higher or suspected arrhythmia [17]. Nevertheless, 60% of municipalities in our survey provided it to every examinee, most often in towns and villages, at a unit price of about 1,430 JPY. The 211 respondents alone reported roughly 652,000 ECGs a year, about 0.9 billion JPY at the median unit price before any downstream testing. Nearly nine in ten perceived no burden. A test that is cheap per examinee, bundled into contracts and free of visible workload gives municipalities little reason to reassess it. The physician examination raises a related question. Where municipalities could quantify referrals after abnormal physical findings, the yield was low, in keeping with trials in which general health checks did not reduce mortality [13]; few municipalities held such figures. Cost figures were similarly scarce: one in seven municipalities held a separate figure and two in five held none. Check-up costs are recorded in settled accounts, often as contract fees that bundle the examination with other items. “No figure” answers therefore probably reflect the effort of extracting them for a survey rather than missing records. The examination is a statutory element, and proponents argue that periodic examinations build a trusting patient–physician relationship [32]. A review found that general health checks improved patient-reported outcomes but not mortality or cardiovascular events [33]. Whether the examination should remain a routine component of population-based check-ups deserves evaluation, which would require yield and cost data that municipalities do not currently hold. Both components may be candidates for structured de-implementation or redesign [34, 35], and a national evidence-grading body would need to review the content of statutory packages as well as optional programmes.

### Strengths and limitations

Strengths are the census design, item-level description of six domains, collection of costs and volumes, and the combination of closed and open-ended items. The study also has limitations. First, the response rate was low (12.3%) despite two reminders, less than half that of the 2025 survey (26.8%) [16]. Possible reasons are the longer and more specific questionnaire, the need to consult several divisions, and a survey period that spanned the April change of fiscal year and staff rotation. Respondents resembled non-respondents on all measured characteristics, with only minor imbalances in population size and clinic density and a borderline difference in public-health-centre status (SMD 0.099). Even so, responding municipalities may be more engaged with preventive-service policy, so implementation rates and the completeness of cost data may be overestimated. We compared only observed characteristics and did not adjust for non-response, so bias from unobserved factors remains possible, and physician density was available only at the level of the secondary medical area. We also did not survey the 23 special wards of Tokyo, all of which operate their own public health centres, so cities of this type are under-represented.

Second, all data were self-reported by the health check-up division and not verified against records. For services run by other bodies, such as prefectural public health centres and boards of education, “do not know” answers may reflect the respondent’s remit rather than the absence of a service. We transcribed costs and volumes from free text with rule-based parsing and checked every value, but some ambiguity remains. Third, several sections had small numerators (four child/adolescent programmes, 17 STI programmes), so their descriptions are illustrative rather than representative. Fourth, USPSTF recommendations are specific to age, sex and risk and rest on US evidence. We used them, with Japanese clinical practice guidelines and national programme standards, as reference points and not as prescriptions for Japan. Fifth, the study group chose the six domains, which are not a representative sample of municipal preventive services. The survey also measured municipal provision rather than residents’ access or uptake, so low municipal provision does not show that residents lack the service. Finally, the cross-sectional design precludes causal inference about the determinants of implementation.

## Conclusions

This survey, with its low response rate, describes the implementation structures of six preventive services in Japanese municipalities and the structural barriers associated with them. These barriers were statutory allocation of STI testing to prefectural public health centres, separation of school and community mental-health systems, workforce and budget constraints, the absence of national guidance for several services, and the bundling of low-value tests into statutory check-up packages. Where municipal provision of a recommended service was low, the pattern pointed to these structures rather than to rejection of the evidence. Implementation support for Grade A and B services may need to work across jurisdictional boundaries, through prefecture–municipality coordination, postal self-sampling, cross-sectoral referral pathways and brief validated instruments in existing check-ups. De-implementation of universal ECG, sputum cytology and age-only CT screening, and evaluation of the yield of the physician examination, may in turn require a national evidence-grading function with authority over the content of statutory programmes.

## Supporting information

Additional file 1: Questionnaire

## List of abbreviations

CI: confidence interval
CT: computed tomography
ECG: electrocardiography
FY: fiscal year
IQR: interquartile range
JPPSTF: Japan Preventive Services Task Force
LDCT: low-dose computed tomography
MHLW: Ministry of Health, Labour and Welfare
NCC: National Cancer Center
PHQ: Patient Health Questionnaire
RIJ: Rurality Index for Japan
SDS: Self-rating Depression Scale
SMD: standardised mean difference
STI: sexually transmitted infection
USPSTF: US Preventive Services Task Force.

## Declarations

### Ethics approval and consent to participate

The institutional review board offices of the National Hospital Organization Nagasaki Medical Center and Kurume University reviewed the study plan. Both offices decided that formal ethics committee review was not required, in accordance with the Ethical Guidelines for Medical and Biological Research Involving Human Subjects (Ministry of Education, Culture, Sports, Science and Technology; Ministry of Health, Labour and Welfare; and Ministry of Economy, Trade and Industry, Japan, 2021). The survey collected no personal identifying information and described municipal administrative entities, not individual human subjects. We informed participating municipalities of the study objectives and the intended use of the data and treated return of the questionnaire as agreement to participate. We used the data for research only.

## Consent for publication

Not applicable.

## Availability of data and materials

The dataset is not publicly available because individual municipalities could be identified. It can be obtained from the corresponding author on reasonable request.

## Authors’ contributions

HM designed the study, led data collection, analysed the data and wrote the first draft. KMuk and KMi contributed to the study design, interpreted the findings, revised the manuscript critically for important intellectual content and supervised the study. KH, AS, MS, MF and YT interpreted the findings and revised the manuscript critically. All authors approved the final manuscript and accept accountability for all aspects of the work.

## Data Availability

The dataset is not publicly available because individual municipalities could be identified. All data produced in the present study are available upon reasonable request to the corresponding author.

## Acknowledgements

We thank the responding municipalities and Knowledge Dataservice Co., Ltd. (Kyoto, Japan) for survey distribution and response management. This work was conducted as part of the JPPSTF project commissioned by EVIDENCE STUDIO; the contract was established with Kurume University. Claude (Anthropic) assisted with language editing of the manuscript, as described in Methods.

## Additional files

Additional file 1 (Additional_file_1.docx; Word document). Survey questionnaire: English translation of the Japanese questionnaire sent to municipalities.

Additional file 2 (Additional_file_2.docx; Word document). Supplementary tables: Table S1, characteristics of the responding municipalities; Table S2, prefecture-level response rates with Wilson 95% confidence intervals; Table S3, response rates by region; Table S4, implementation by municipality characteristics (exploratory); Tables S5–S9, detailed results for the physician examination, STI screening, depression screening, lung cancer screening and electrocardiography.

