## Additional file 1: Questionnaire for "A nationwide cross-sectional survey of operational structures, costs, and barriers in six municipal preventive services in Japan"

### Additional file 1. Survey questionnaire (English translation)

This is an English translation of the Japanese questionnaire (version of 20 February 2026) that was distributed as a web form and as a PDF/Word file. Square boxes (☐) are answer options. Routing instructions are shown in italics. Contact telephone numbers and e-mail addresses have been omitted.

#### Nationwide survey of preventive medicine programmes in municipalities: second survey

##### Request for cooperation

This study aims to describe how preventive medicine programmes are implemented in municipalities throughout Japan and to provide basic information for evidence-based policy on preventive medicine.

The survey is commissioned by EVIDENCE STUDIO (a general incorporated association) and is conducted as part of the research of the Japan Preventive Services Task Force (JPPSTF).

In Japan, programmes based on statute coexist with health check-ups and screening that municipalities provide voluntarily according to local characteristics and residents’ needs, but nationwide data on actual practice are insufficient.

In the first survey, 467 municipalities cooperated and provided important data, for which we are very grateful. Results will be sent to responding municipalities in due course.

In this second survey we ask in detail about six areas: physician examination (a face-to-face physical examination), testing for sexually transmitted infections, screening for depressive symptoms in children and adolescents and in adults, lung cancer screening, and electrocardiography screening. Aggregated results will be shared with cooperating municipalities later. We hope they will be useful for future policy-making in your municipality and ask for your cooperation.

##### Outline of the survey

- Time required: expected to be within about 20 minutes.
- Deadline: 30 April 2026 (we would appreciate a reply by 31 March 2026 if possible).
- Target department: the department responsible for health check-ups and screening in the municipality.
- Handling: answers will not be used for any purpose other than research, and the names of individual municipalities and personal information will not be made public.
- Submission: by web (Google Forms) or on paper (by post, or by e-mailing the completed PDF).
- Postage: we regret that postage for paper submission is borne by the municipality.

Principal investigator: Hideki Mori, Department of General Internal Medicine, National Hospital Organization Nagasaki Medical Center, 2-1001-1 Kubara, Omura, Nagasaki 856-8562, Japan.

#### Part 1. Municipality and respondent information

E-mail address; prefecture; municipality; name of respondent; department of respondent; telephone number (we may contact you if we need to check the content of an answer for research purposes).

#### Part 2. Questions for the municipality (six areas)

The survey consists of six themes: [A] physician examination in health check-ups; [B] screening for sexually transmitted infections; [C] screening for depressive symptoms in children and adolescents; [D] screening for depressive symptoms in adults; [E] lung cancer screening; [F] electrocardiography screening. The time required for each theme depends on the answers, but the whole survey is expected to take within about 20 minutes.

Notes for respondents: answers will be aggregated statistically, and individual municipalities and medical institutions will not be identified. For each question, select the applicable items or write the relevant information. If something is unclear, select “unknown” or “not applicable”.

#### [A] Physician examination (face-to-face physical examination) in health check-ups

Please answer, as far as you know, about the physician examination (face-to-face physical examination, such as auscultation of the lungs and heart) in the health check-ups your municipality provides, such as the Specific Health Check-up and the health check-up for people aged 75 years and older. If known, please answer for the most recent fiscal year.

**A-1. In the health check-ups your municipality provides (Specific Health Check-up, check-up for people aged 75 years and older, and others), do you have a figure for the cost of the physician examination?** (Select one.)

- ☐ We have a figure for the physician examination alone, separate from other tests and administrative costs. *(Go to A-2 and A-3.)*
- ☐ We have no separate figure for the physician examination, but we have an approximate figure for the total cost of the related check-ups. *(Go to A-2 and A-3.)*
- ☐ We have no figure. *(Go to A-3.)*

**A-2. Please give the following costs of the physician examination.** (Approximate figures are fine; answer only the items you know and leave the others blank. Please give actual amounts based on the most recent settled accounts.)

- Total annual cost: about ____ ten-thousand yen (fiscal year ____). Example: about 1.2 million yen (FY2023).
- Cost per medical institution: about ____ ten-thousand yen (fiscal year ____). If check-ups are contracted as a package to medical institutions, give the approximate amount per institution of the contract fee for check-ups; an exact apportionment is not needed. Example: about 300,000 yen (FY2023).
- Cost for one physician working a half day: about ____ ten-thousand yen (fiscal year ____). Example: about 40,000 yen (FY2023).
- Cost for one physician working a full day: about ____ ten-thousand yen (fiscal year ____). Example: about 80,000 yen (FY2023).
- Cost per examinee per check-up: about ____ yen. Example: about 1,000 yen (FY2023).

**A-3. Are there issues other than cost regarding the physician examination?** (Select all that apply.)

- ☐ Difficult to secure physicians
- ☐ Difficult to secure contracted medical institutions
- ☐ Administrative burden (for example, recording and managing examination results is cumbersome)
- ☐ Time burden in conducting check-ups
- ☐ Complaints or requests from examinees
- ☐ Variation in the quality of examination
- ☐ No particular issues
- ☐ Other: ( ____ )

**A-4. When the physician’s physical examination (cervical lymph nodes, thyroid, lungs, heart sounds) finds an abnormality, how often is the examinee referred to a medical institution? Please also describe the main reasons for referral.** (Free text.)

**Opinions and issues regarding the physician examination (optional).** (Free text.)

#### [B] Screening for sexually transmitted infections for the general population (excluding antenatal check-ups)

This section asks about screening for sexually transmitted infections that your municipality provides for the general population. Target diseases: HIV infection, syphilis, chlamydial infection and gonococcal infection. Antenatal check-ups are excluded.

**B-0a. Does your municipality provide screening for the general population (excluding pregnant women) for one or more of HIV infection, syphilis, chlamydial infection and gonococcal infection?** (Select one.)

- ☐ Implemented (including from this fiscal year). *(Go to B-1.)* Select “implemented” if even one of the four diseases is covered.
- ☐ Planned or under consideration. *(Go to the non-implementation section.)*
- ☐ Not implemented. *(Go to the non-implementation section.)*

##### [B-I] Testing for sexually transmitted infections for the general population

*(Only municipalities that selected “implemented” in B-0a.)*

**B-1. Fiscal year of the answers.** Please answer for the most recent fiscal year for which information is available. If testing is not provided this fiscal year, choose the most recent year in which it was provided and describe that year. Fiscal year: ____.

**B-2. Target diseases.** (Select all that apply.) ☐ HIV infection ☐ Syphilis ☐ Chlamydial infection ☐ Gonococcal infection

**B-3. Place where residents are tested.** (Select all that apply, for each of the four diseases.)

Options: public health centre or municipal health centre / contracted medical institution (hospital or clinic outpatient department) / mass check-up or screening venue (including temporary venues) / mobile or outreach screening / postal or self-sampling kit / not implemented.

**B-4. How examinees are identified.** (Select all that apply, for each of the four diseases.)

Options: named (name and contact details obtained) / anonymous (managed by a code) / examinee can choose named or anonymous / unknown / not implemented.

**B-5. Who is eligible.** (Select all that apply, for each of the four diseases.)

Options: anyone who wishes (self-referral) / age criteria (for example, people aged X or younger, or X or older) / people at high risk (for example, multiple partners, history of infection) / contacts (partner notification, contact from the public health centre) / specific groups (for example, students, night workers, foreign residents) / not implemented.

**B-5 supplement. Sex of examinees.** (Select one.) ☐ Men only ☐ Women only ☐ Any sex

**B-6. Results for the fiscal year.**

- Annual number of people tested (approximate figures are fine; leave blank if unknown): HIV infection ____; syphilis ____; chlamydial infection ____; gonococcal infection ____.
- Procedure when a test is positive (optional; free text).
- Cost to the examinee (for each of the four diseases): none (fully publicly funded) / partly paid by the examinee / fully paid by the examinee / not implemented.

**B-7. Which of the following do you regard as issues in operating screening for sexually transmitted infections?** (Select all that apply.)

- ☐ The financial burden of implementation is large
- ☐ Difficult to secure testing capacity (contracted medical institutions, laboratories)
- ☐ Issues in ensuring anonymity and privacy
- ☐ Difficult to address stigma (prejudice and discrimination) towards the target population
- ☐ Difficult to publicise the service to the target population
- ☐ The procedure after a positive test (explaining results, confirmatory testing, recommending a medical visit) is complicated
- ☐ Difficult to provide multilingual support
- ☐ Difficult to provide evening or weekend services
- ☐ Difficult to handle recommendation of testing and provision of information to partners
- ☐ Other: ( ____ )

**B-8. Operational innovations, use of test results, future issues (optional).** (Free text.)

##### [B, not implemented] Reasons for non-implementation

*(Only municipalities that selected “planned or under consideration” or “not implemented”.)*

We ask municipalities that do not provide, or are planning or considering, testing for sexually transmitted infections (HIV infection, syphilis, chlamydial infection, gonococcal infection) for the general population. To understand the background and issues and to improve the system, please answer the following.

**B-U1. Reasons for not implementing.** (Select all that apply.)

- ☐ The financial burden of implementation is large
- ☐ Difficult to secure laboratories or contractors
- ☐ Difficult to secure or build an operational structure (staff, venue, procedure after testing)
- ☐ Insufficient information on the value and necessity of screening
- ☐ Difficult to publicise the service to potential examinees
- ☐ Difficult to address stigma (prejudice towards sexually transmitted infections)
- ☐ Other: ( ____ )

**B-U2. Have you ever considered implementation?** (Select one.) ☐ Yes ☐ No ☐ Do not know

**B-U3. Issues for implementation and support needed (optional).** (Free text.)

#### [C] Screening for depressive symptoms in children and adolescents

In Japan there are no nationally organised data on municipal programmes for screening depressive symptoms in children and adolescents or on systematic screening through schools. This survey aims to describe implementation and issues in municipalities, schools and related organisations and to provide basic information for evidence-based policy.

**C-0a. Implementation as a municipal programme.** ☐ Implemented *(go to C-1)* ☐ Planned or under consideration *(go to the non-implementation section)* ☐ Not implemented *(go to the non-implementation section)*

**C-0b. Screening of pupils for depressive symptoms in elementary and junior high schools in your municipality.** This includes screening in any form, such as school health check-ups, interviews by school counsellors and questionnaire surveys. (Select one.)

- ☐ We know that it is implemented
- ☐ We know that it is planned or under consideration
- ☐ We know that it is not implemented
- ☐ Do not know (outside our jurisdiction, not ascertained, etc.)

##### [C-I] Details of implementation by the municipality

*(Only if “implemented” was selected in C-0a.)*

**C-1. Fiscal year of the answers:** ____.

**C-2. Target grades or ages.** (Select all that apply.) ☐ Elementary school pupils ☐ Junior high school pupils ☐ High school pupils ☐ Specified by age ( ____ ) ☐ Other: ( ____ )

**C-3. How participants are selected.** (Select all that apply.)

- ☐ All (everyone in the target grades or ages)
- ☐ People at high risk
- ☐ People for whom the school, guardians or others have sought consultation or made a referral
- ☐ People who request testing
- ☐ Other: ( ____ )

**C-4. Timing and frequency.** (Select all that apply.) ☐ Once a year ☐ At transition between grades ☐ Only during specific periods ☐ Other: ( ____ )

**C-5. Method.** (Select all that apply.) ☐ Paper questionnaire ☐ Online (web) questionnaire ☐ Face-to-face individual interview ☐ Online interview ☐ Telephone interview ☐ Other: ( ____ )

If you use an assessment scale or tool, please name it (optional; free text).

**C-6. Provider.** (Select all that apply.) ☐ Municipal staff such as public health nurses ☐ Medical institutions such as psychiatry or paediatrics (contracted) ☐ External organisations such as non-profit organisations (contracted) ☐ Other: ( ____ )

**C-7. Follow-up.** (Select all that apply.)

- ☐ No follow-up
- ☐ Regular follow-up for those who need it (including regular follow-up by contracted medical institutions)
- ☐ As needed only
- ☐ Other: ( ____ )

**C-8. Implementation system.** (Select all that apply.)

- ☐ An emergency response manual or guideline for people at high risk
- ☐ A referral system to medical institutions
- ☐ A system for providing information to schools and guardians
- ☐ Continuous tracking and support (follow-up)
- ☐ Links with community support systems such as community support centres
- ☐ Other: ( ____ )

**C-9. Annual results.** Number screened in the most recent fiscal year (approximate figures are fine; leave blank if unknown): ____ people per year (fiscal year ____).

**C-10. Operational issues.** (Select all that apply.)

- ☐ Staff shortage
- ☐ Lack of funding for implementation
- ☐ Difficulty ensuring consent and privacy
- ☐ Difficulty building an emergency response system for people at high risk
- ☐ Difficulty addressing prejudice (stigma)
- ☐ Time burden
- ☐ Difficulty dividing roles and coordinating with schools and related organisations
- ☐ Other: ( ____ )

**C-11. Operational innovations, outcomes, future issues (optional).** (Free text.) *(Go to section D.)*

##### [C, not implemented] Reasons for non-implementation

*(Only if “planned or under consideration” or “not implemented” was selected as a municipal programme.)*

**C-U1. Reasons for not implementing.** (Select all that apply.)

- ☐ Insufficient budget for implementation
- ☐ Difficult to secure the staff needed (persons in charge, professionals)
- ☐ Difficult to secure the time needed for continuous follow-up
- ☐ The division of roles and the method of coordination with schools are unclear
- ☐ Difficult to identify and coordinate the target population
- ☐ Outside our jurisdiction, so difficult to ascertain and coordinate
- ☐ No standard procedure or guideline for implementation
- ☐ Insufficient knowledge and evidence on the necessity of screening
- ☐ Insufficient training opportunities for those who would conduct screening
- ☐ The benefits and outcomes of introduction are unclear
- ☐ Concern about the emergency response system for people at high risk
- ☐ Concern about information management and privacy protection
- ☐ Other: ( ____ )

**C-U2. Future direction.** (Select one.) ☐ Considering implementation ☐ No plan to implement for the time being ☐ Undecided

**C-U3. Issues for implementation and support needed (optional).** (Free text.)

#### [D] Screening for depressive symptoms in adults, including older people

This section concerns screening for depressive symptoms in adults in general, including older people. Screening for postpartum depression in women within one year after childbirth is excluded.

**D-0a. Implementation as a municipal programme** (excluding postpartum depression screening). (Select one.) ☐ Implemented *(go to D-1)* ☐ Planned or under consideration *(go to the non-implementation section)* ☐ Not implemented *(go to the non-implementation section)*

##### [D-I] Details of implementation by the municipality

*(If “implemented” was selected in D-0a.)*

**D-1. Target population.** (Select all that apply.)

- ☐ All adult residents, including older people
- ☐ People in specific age groups (for example, aged X or older, aged X to Y, at five-year intervals from age X)
- ☐ People in financial hardship (public assistance recipients, low-income groups)
- ☐ Users of disability welfare services, or people with a history of mental illness
- ☐ People with difficulty in employment, or unemployed people
- ☐ People suspected of being isolated (for example, living alone)
- ☐ Other: ( ____ )

**D-2. Timing and frequency.** (Select all that apply.)

- ☐ Regularly once a year
- ☐ Regularly several times (for example, monthly or several times a year)
- ☐ Together with the National Health Insurance Specific Health Check-up or other check-ups
- ☐ As needed (invited by the municipality)
- ☐ Concentrated in campaign periods
- ☐ Other: ( ____ )

**D-3. Method.** (Select all that apply.) ☐ Paper questionnaire ☐ Online (web) questionnaire ☐ Face-to-face individual interview ☐ Online interview ☐ Telephone interview ☐ Other: ( ____ )

If you use an assessment scale, please name it (optional; free text; for example PHQ-9, K6, GDS, GHQ-12).

**D-4. Provider.** (Select all that apply.)

- ☐ Municipality (staff such as public health nurses)
- ☐ Primary care institutions such as family physicians, general clinics and clinics (contracted)
- ☐ Specialists and specialist institutions such as psychiatry or psychosomatic medicine (contracted)
- ☐ Community comprehensive support centre
- ☐ Welfare consultation desk
- ☐ Other: ( ____ )

**D-5. Follow-up system.** (Select all that apply.)

- ☐ Emergency response manual for people at high risk
- ☐ Referral system to medical institutions, psychiatry, etc.
- ☐ System for continuous follow-up (regular monitoring, interviews, etc.)
- ☐ Links with community support systems such as community comprehensive support centres
- ☐ Other: ( ____ )

**D-6. Fiscal year of the answers:** ____.

**D-7. Annual results.** Number screened: about ____ people per year. Number who visited a medical institution per year (optional): about ____ people per year. (Approximate figures are fine; leave blank if unknown.)

**D-8. Operational issues.** (Select all that apply.)

- ☐ Difficult to secure a budget for implementation
- ☐ Shortage of staff and professionals able to respond
- ☐ Inadequate support system for people at high risk
- ☐ Difficult to deal with personal information and privacy
- ☐ Difficult to obtain consent from and explain to residents (informed consent)
- ☐ Difficult to publicise the service to and motivate the target population
- ☐ The method of coordination with support departments (mental health, welfare, etc.) is unclear
- ☐ Difficult to address stigma (prejudice) and explain to residents
- ☐ Other: ( ____ )

**D-9. Opinions, issues and innovations regarding this section (optional).** (Free text.)

##### [D, not implemented]

*(If “not implemented” or “planned or under consideration” was selected as a municipal programme.)*

**D-U1. Reasons for not implementing.** (Select all that apply.)

- ☐ Difficult to secure a budget for implementation
- ☐ Shortage of staff and professionals able to respond
- ☐ Insufficient evidence on the necessity of screening
- ☐ Lack of information on the value and effectiveness of implementation
- ☐ Shortage of places to refer people at high risk after they are identified (medical care, consultation desks)
- ☐ The burden of obtaining consent from and explaining to residents is large
- ☐ The division of roles with related departments (mental health, medical care, welfare) is unclear
- ☐ Difficult to address stigma (prejudice) and explain to residents
- ☐ The target population is hard to identify, or needs are hard to see
- ☐ Other: ( ____ )

**D-U2. Future direction.** (Select one.) ☐ Considering implementation ☐ No plan to implement for the time being ☐ Undecided

**D-U3. Reasons for non-implementation and issues for future consideration (optional).** (Free text.)

#### [E] Lung cancer screening

In April 2025 the National Cancer Center published the 2025 edition of its evidence-based guideline for lung cancer screening. In this guideline, low-dose CT for heavy smokers was newly given a Grade A recommendation, and its implementation as population-based and opportunistic screening is recommended (target age 50–74 years, screening interval once a year).

In light of this revision, this survey aims to describe the current implementation of lung cancer screening in your municipality, issues, and preparation for transition to the new guideline, as a reference for future development of the system.

**Does your municipality currently provide lung cancer screening?** ☐ Yes *(go to E-1)* ☐ No *(go to E-3)* ☐ Do not know *(go to E-3)*

**E-1. Lung cancer screening provided.** *(If any of chest radiography, sputum cytology or CT is provided.)* Which of the following does your municipality currently provide? (Select all that apply.)

- ☐ Chest radiography (X-ray)
- ☐ Sputum cytology
- ☐ Low-dose chest CT (LDCT) or conventional chest CT screening
- ☐ Other: ( ____ )

**Which standards or guidelines do you refer to when providing lung cancer screening?** (Select all that apply.)

- ☐ Ministry of Health, Labour and Welfare, “Guidelines for focused cancer prevention health education and cancer screening” (partially revised 24 December 2025)
- ☐ Evidence-based guideline for lung cancer screening (2025 edition, National Cancer Center)
- ☐ Japan Lung Cancer Society lung cancer screening guideline
- ☐ No particular reference standard
- ☐ Other: ( ____ )

**Does your municipality currently provide lung cancer screening by low-dose chest CT (LDCT) or conventional chest CT?** (Select one.)

- ☐ We provide lung cancer screening by LDCT or conventional chest CT. *(Go to E-2.)*
- ☐ We do not provide lung cancer screening by LDCT or conventional chest CT. *(Go to E-3.)*

##### E-2. If lung cancer screening by LDCT or conventional chest CT is provided

**E-2a. Criteria for selecting people for CT-based lung cancer screening.** (Select all that apply.)

- ☐ Age criteria (for example, 50–74 years)
- ☐ Selected by smoking history (for example, 30 pack-years or more, smoking index of 600 or more)
- ☐ Within 15 years of quitting smoking
- ☐ Individual judgement by a physician or public health nurse
- ☐ No particular selection criteria
- ☐ Other: ( ____ )

**E-2b. Operational issues.** (Select all that apply.)

- ☐ Large cost burden or high operating costs
- ☐ Systems for image reading, work-up and follow-up are not in place
- ☐ Difficult to explain radiation exposure to residents and obtain consent
- ☐ Difficult to ascertain the risk of the target population (smoking history, etc.)
- ☐ Other: ( ____ )

**E-2c. Opinions, issues and future direction regarding lung cancer screening (optional).** (Free text.)

##### E-3. Reasons for not providing, or for planning or considering, LDCT or conventional chest CT screening

(Select all that apply.)

- ☐ Shortage of medical institutions and screening organisations able to provide it
- ☐ Difficult to secure a budget
- ☐ Difficult to secure reading physicians (physicians who interpret CT images)
- ☐ Difficult to select eligible persons
- ☐ Difficult to identify eligible persons
- ☐ Difficult to establish a system for work-up examinations
- ☐ A system for providing information and explanation to examinees is needed
- ☐ We consider the existing chest radiography sufficient
- ☐ No request or need from residents
- ☐ Lack of information on the guideline revision
- ☐ We recognise the need for introduction, but preparation takes time
- ☐ Other: ( ____ )

**Opinions, issues and future direction regarding lung cancer screening (optional).** (Free text.)

#### [F] Electrocardiography screening

Purpose: this section aims to describe the implementation of electrocardiography (ECG) screening in your municipality as basic information for considering future review and rationalisation.

Please answer for each of the following three check-up categories.

1. Check-ups for young adults (under 40 years): only the municipality’s own check-up programmes for residents. School check-ups and employer check-ups are not included.
2. Specific Health Check-up (40–74 years).
3. Health check-up for people aged 75 years and older. If the wide-area union is the implementing body and you do not know the situation, you need not answer.

Figures may be approximate values for the most recent fiscal year. For items that are difficult to ascertain, leave them blank or select “unknown” or “not ascertained”.

##### F-1. ECG in check-ups for young adults (under 40 years; municipal programmes only)

**F-1-1. Implementation policy.** (Select all that apply.)

- ☐ Performed for all examinees
- ☐ Performed according to criteria such as age or medical history
- ☐ Performed only when the physician judges it necessary
- ☐ Performed for those who request it
- ☐ Not performed / unknown
- ☐ Other: ( ____ )

**F-1-2. Annual volume.** Fiscal year ____; ECGs performed: ____ per year. (Approximate figures are fine; leave blank if unknown.)

**F-1-3. Cost.** Annual expenditure: ____ ten-thousand yen per year; unit price: ____ yen per test. (Approximate figures are fine; leave blank if unknown.)

**F-1-4. Perceived practical burden.** (Select all that apply.)

- ☐ Equipment management and interpretation are a heavy burden
- ☐ Contract costs or unit prices are high
- ☐ No particular burden
- ☐ Not performed / unknown
- ☐ Other: ( ____ )

**F-1-5. Opinions and issues regarding continuation or review of the programme (optional).** (Free text.)

##### F-2. ECG in the Specific Health Check-up (40–74 years)

**F-2-1. Implementation policy.** (Select all that apply; leave blank if unknown.)

- ☐ Performed for all examinees in principle
- ☐ Performed according to criteria such as age or medical history
- ☐ Performed only when the physician judges it necessary
- ☐ Performed only for those who request it
- ☐ Not performed / unknown
- ☐ Other: ( ____ )

**F-2-2. Annual volume.** Fiscal year ____; ECGs performed: ____ per year.

**F-2-3. Cost.** Annual expenditure: ____ ten-thousand yen per year; unit price: ____ yen per test.

**F-2-4. Perceived practical burden.** (Select all that apply.)

- ☐ The number of tests is large, and administration and interpretation are cumbersome
- ☐ Contract coordination with the medical association and contracted organisations is complicated
- ☐ Equipment management and quality control are a burden
- ☐ No particular burden
- ☐ Not performed / unknown
- ☐ Other: ( ____ )

**F-2-5. Operational burden and intention to review (optional).** (Free text.)

##### F-3. ECG in the health check-up for people aged 75 years and older

This check-up is led by the wide-area union for medical care for people aged 75 years and older, but please answer as far as your municipality knows. If not ascertained, select “unknown” and leave the items below blank.

**F-3-1. Implementation policy.** (Select all that apply.)

- ☐ Performed for all examinees in principle
- ☐ Performed according to criteria such as age or medical history
- ☐ Performed only when the physician judges it necessary
- ☐ Performed only for those who request it
- ☐ Not performed / unknown
- ☐ Other: ( ____ )

**F-3-2. Annual number of tests.** Fiscal year ____; ECGs performed: ____ per year.

**F-3-3. Cost.** Annual expenditure: ____ ten-thousand yen per year; unit price: ____ yen per test.

**F-3-4. Perceived practical burden.** (Select all that apply.) ☐ Implementation and aggregation are a heavy burden ☐ No particular burden ☐ Other: ( ____ )

**F-3-5. Opinions, issues and suggestions for improvement (optional).** (Free text.)

Thank you for your cooperation.
