## Additional file 2: Supplementary tables for "A nationwide cross-sectional survey of operational structures, costs, and barriers in six municipal preventive services in Japan"

**Table S1. Characteristics of the 211 responding municipalities**

| Characteristic | Respondents, n (%) | Municipalities in frame, n | Response rate, % |
| --- | --- | --- | --- |
| Population size |  |  |  |
| <10000 | 68 (32.2) | 543 | 12.5 |
| 10000–99999 | 107 (50.7) | 920 | 11.6 |
| 100000–999999 | 33 (15.6) | 244 | 13.5 |
| ≥1000000 | 3 (1.4) | 11 | 27.3 |
| Municipality type |  |  |  |
| City | 93 (44.1) | 792 | 11.7 |
| Town | 98 (46.4) | 743 | 13.2 |
| Village | 20 (9.5) | 183 | 10.9 |
| Region |  |  |  |
| Hokkaido | 21 (10.0) | 179 | 11.7 |
| Tohoku | 36 (17.1) | 227 | 15.9 |
| Kanto | 28 (13.3) | 293 | 9.6 |
| Chubu | 43 (20.4) | 316 | 13.6 |
| Kinki | 26 (12.3) | 227 | 11.5 |
| Chugoku | 11 (5.2) | 107 | 10.3 |
| Shikoku | 6 (2.8) | 95 | 6.3 |
| Kyushu-Okinawa | 40 (19.0) | 274 | 14.6 |
| City operating its own public health centre | 15 (7.1) | 87 | 17.2 |

Survey frame: 1718 cities, towns and villages (special wards of Tokyo not surveyed). Population is from the Basic Resident Register (1 January 2025). Percentages in the second column are column percentages; the last column gives the proportion of municipalities in each category that responded.

**Table S2. Response rates by prefecture (survey frame of 1718 municipalities)**

| Prefecture | Responded, n | Municipalities, n | Response rate, % | Wilson 95% CI |
| --- | --- | --- | --- | --- |
| Hokkaido | 21 | 179 | 11.7 | 7.8–17.3 |
| Aomori | 7 | 40 | 17.5 | 8.7–31.9 |
| Iwate | 4 | 33 | 12.1 | 4.8–27.3 |
| Miyagi | 7 | 35 | 20.0 | 10.0–35.9 |
| Akita | 3 | 25 | 12.0 | 4.2–30.0 |
| Yamagata | 5 | 35 | 14.3 | 6.3–29.4 |
| Fukushima | 10 | 59 | 16.9 | 9.5–28.5 |
| Ibaraki | 8 | 44 | 18.2 | 9.5–32.0 |
| Tochigi | 1 | 25 | 4.0 | 0.7–19.5 |
| Gunma | 2 | 35 | 5.7 | 1.6–18.6 |
| Saitama | 4 | 63 | 6.3 | 2.5–15.2 |
| Chiba | 7 | 54 | 13.0 | 6.4–24.4 |
| Tokyo | 1 | 39 | 2.6 | 0.5–13.2 |
| Kanagawa | 5 | 33 | 15.2 | 6.7–30.9 |
| Niigata | 6 | 30 | 20.0 | 9.5–37.3 |
| Toyama | 2 | 15 | 13.3 | 3.7–37.9 |
| Ishikawa | 2 | 19 | 10.5 | 2.9–31.4 |
| Fukui | 1 | 17 | 5.9 | 1.0–27.0 |
| Yamanashi | 3 | 27 | 11.1 | 3.9–28.1 |
| Nagano | 10 | 77 | 13.0 | 7.2–22.3 |
| Gifu | 6 | 42 | 14.3 | 6.7–27.8 |
| Shizuoka | 7 | 35 | 20.0 | 10.0–35.9 |
| Aichi | 6 | 54 | 11.1 | 5.2–22.2 |
| Mie | 4 | 29 | 13.8 | 5.5–30.6 |
| Shiga | 3 | 19 | 15.8 | 5.5–37.6 |
| Kyoto | 6 | 26 | 23.1 | 11.0–42.1 |
| Osaka | 4 | 43 | 9.3 | 3.7–21.6 |
| Hyogo | 5 | 41 | 12.2 | 5.3–25.5 |
| Nara | 1 | 39 | 2.6 | 0.5–13.2 |
| Wakayama | 3 | 30 | 10.0 | 3.5–25.6 |
| Tottori | 1 | 19 | 5.3 | 0.9–24.6 |
| Shimane | 2 | 19 | 10.5 | 2.9–31.4 |
| Okayama | 3 | 27 | 11.1 | 3.9–28.1 |
| Hiroshima | 3 | 23 | 13.0 | 4.5–32.1 |
| Yamaguchi | 2 | 19 | 10.5 | 2.9–31.4 |
| Tokushima | 1 | 24 | 4.2 | 0.7–20.2 |
| Kagawa | 1 | 17 | 5.9 | 1.0–27.0 |
| Ehime | 2 | 20 | 10.0 | 2.8–30.1 |
| Kochi | 2 | 34 | 5.9 | 1.6–19.1 |
| Fukuoka | 9 | 60 | 15.0 | 8.1–26.1 |
| Saga | 0 | 20 | 0.0 | 0.0–16.1 |
| Nagasaki | 5 | 21 | 23.8 | 10.6–45.1 |
| Kumamoto | 7 | 45 | 15.6 | 7.7–28.8 |
| Oita | 0 | 18 | 0.0 | 0.0–17.6 |
| Miyazaki | 4 | 26 | 15.4 | 6.2–33.5 |
| Kagoshima | 9 | 43 | 20.9 | 11.4–35.2 |
| Okinawa | 6 | 41 | 14.6 | 6.9–28.4 |

Tokyo excludes the 23 special wards, which were not surveyed.

**Table S3. Response rates by region**

| Region | Responded, n | Municipalities, n | Response rate, % |
| --- | --- | --- | --- |
| Hokkaido | 21 | 179 | 11.7 |
| Tohoku | 36 | 227 | 15.9 |
| Kanto | 28 | 293 | 9.6 |
| Chubu | 43 | 316 | 13.6 |
| Kinki | 26 | 227 | 11.5 |
| Chugoku | 11 | 107 | 10.3 |
| Shikoku | 6 | 95 | 6.3 |
| Kyushu-Okinawa | 40 | 274 | 14.6 |

**Table S4. Implementation by municipality characteristics (exploratory)**

| Domain | Group | n/N | % (Wilson 95% CI) |
| --- | --- | --- | --- |
| STI screening | City | 16/93 | 17.2 (10.9–26.1) |
| STI screening | Town | 0/98 | 0.0 (0.0–3.8) |
| STI screening | Village | 1/20 | 5.0 (0.9–23.6) |
| STI screening | Population <10000 | 1/68 | 1.5 (0.3–7.9) |
| STI screening | Population 10000–99999 | 0/107 | 0.0 (0.0–3.5) |
| STI screening | Population ≥100000 | 16/36 | 44.4 (29.5–60.4) |
| STI screening | City with own public health centre | 15/15 | 100.0 (79.6–100.0) |
| STI screening | No own public health centre | 2/196 | 1.0 (0.3–3.6) |
| STI screening | P (municipality type, chi-square) / P (public health centre, Fisher) |  | <0.001 / <0.001 |
| Adult depression screening | City | 11/93 | 11.8 (6.7–19.9) |
| Adult depression screening | Town | 9/98 | 9.2 (4.9–16.5) |
| Adult depression screening | Village | 3/20 | 15.0 (5.2–36.0) |
| Adult depression screening | Population <10000 | 8/68 | 11.8 (6.1–21.5) |
| Adult depression screening | Population 10000–99999 | 12/107 | 11.2 (6.5–18.6) |
| Adult depression screening | Population ≥100000 | 3/36 | 8.3 (2.9–21.8) |
| Adult depression screening | City with own public health centre | 1/15 | 6.7 (1.2–29.8) |
| Adult depression screening | No own public health centre | 22/196 | 11.2 (7.5–16.4) |
| Adult depression screening | P (municipality type, chi-square) / P (public health centre, Fisher) |  | 0.696 / 1.000 |
| CT lung screening | City | 11/93 | 11.8 (6.7–19.9) |
| CT lung screening | Town | 16/98 | 16.3 (10.3–24.9) |
| CT lung screening | Village | 6/20 | 30.0 (14.5–51.9) |
| CT lung screening | Population <10000 | 14/68 | 20.6 (12.7–31.6) |
| CT lung screening | Population 10000–99999 | 16/107 | 15.0 (9.4–22.9) |
| CT lung screening | Population ≥100000 | 3/36 | 8.3 (2.9–21.8) |
| CT lung screening | City with own public health centre | 1/15 | 6.7 (1.2–29.8) |
| CT lung screening | No own public health centre | 32/196 | 16.3 (11.8–22.1) |
| CT lung screening | P (municipality type, chi-square) / P (public health centre, Fisher) |  | 0.123 / 0.475 |

Unadjusted P values; exploratory comparisons.

**Table S5. Physician examination in statutory check-ups (N = 211)**

| Item | n (%) or median (IQR) |
| --- | --- |
| Separate cost figure held for the physician examination | 29 (13.7) |
| Only an approximate figure for the whole check-up held | 94 (44.5) |
| No cost figure held | 88 (41.7) |
| Cost per examinee, JPY, physician component itemised (n = 24) | 2880 (1248–3315) |
| Cost per examinee, JPY, whole check-up only (n = 53) | 5860 (2910–8500) |
| Physician fee per half-day session, JPY (n = 10) | 37500 (31250–75438) |
| Physician fee per full day, JPY (n = 6) | 76500 (70750–84762) |
| Annual total cost, JPY (n = 42) | 8455000 (4102500–54820000) |
| Non-cost issues (multiple choice): none | 107 (50.7) |
| Variation in examination quality | 35 (16.6) |
| Difficulty securing physicians | 31 (14.7) |
| Administrative burden | 28 (13.3) |
| Difficulty securing contracted institutions | 28 (13.3) |
| Time burden | 25 (11.8) |
| Complaints or requests from examinees | 13 (6.2) |
| Referral after abnormal physical findings (free text, n = 78): frequency not ascertained | 17 (21.8) |
| Referral rare or none | 13 (16.7) |
| Left to the examining physician | 11 (14.1) |
| Referral issued when flagged as requiring work-up | 32 (41.0) |
| Provided a number or proportion | 17 (21.8) |

**Table S6. Community STI screening: implementing municipalities and reasons for non-implementation**

| Item | HIV (n = 15) | Syphilis (n = 17) | Chlamydia (n = 11) | Gonorrhoea (n = 3) |
| --- | --- | --- | --- | --- |
| Venue: public health centre | 14 (93.3) | 14 (82.4) | 10 (90.9) | 2 (66.7) |
| Venue: contracted clinic or hospital | 1 (6.7) | 3 (17.6) | 1 (9.1) | 1 (33.3) |
| Venue: postal self-sampling kit | 2 (13.3) | 2 (11.8) | 0 | 0 |
| Anonymous testing | 13 (86.7) | 13 (76.5) | 9 (81.8) | 2 (66.7) |
| Eligibility: self-referral (any resident) | 13 (86.7) | 15 (88.2) | 10 (90.9) | 3 (100) |
| Eligibility: high-risk groups | 2 (13.3) | 1 (5.9) | 0 | 0 |
| Free of charge | 14 (93.3) | 13 (76.5) | 10 (90.9) | 2 (66.7) |
| Annual number tested, median (IQR) | 283 (212–528) | 274 (204–510) | 221 (114–250) | 161 (94–828) |

| Implementers: operational issues (n = 17) | n (%) |
| --- | --- |
| Reaching the target population | 10 (58.8) |
| Multilingual support | 8 (47.1) |
| Evening or weekend provision | 8 (47.1) |
| Securing testing capacity | 5 (29.4) |
| Anonymity or privacy | 5 (29.4) |

| Non-implementers: reasons (n = 193 with valid answer) | n (%) |
| --- | --- |
| Insufficient information on value or necessity | 75 (38.9) |
| Financial burden | 73 (37.8) |
| Difficulty building operational structure | 70 (36.3) |
| Difficulty securing laboratories or contractors | 69 (35.8) |
| Provided by prefecture or public health centre (free text) | 53 (27.5) |
| Stigma | 22 (11.4) |
| Difficulty reaching target population | 19 (9.8) |
| Never considered implementation (n = 194) | 156 (80.4) |

Values are n (%) unless stated. Implementation by public-health-centre status: 15 of 15 cities with their own centre vs 2 of 196 others (Fisher P < 0.001).

**Table S7. Depression screening in children/adolescents and in adults**

| Children/adolescents (N = 211) | n (%) |
| --- | --- |
| Municipal programme implemented / planned / not implemented | 4 (1.9) / 2 (0.9) / 205 (97.2) |
| Awareness of school-based screening: implemented / not implemented / planned / unknown | 15 (7.1) / 32 (15.2) / 1 (0.5) / 163 (77.3) |
| Non-implementers’ reasons (n = 207): outside jurisdiction | 84 (40.6) |
| Unclear division of roles with schools | 82 (39.6) |
| Staff or professional shortage | 75 (36.2) |
| No standard procedure or guideline | 71 (34.3) |
| Insufficient evidence on necessity | 62 (30.0) |
| Unclear benefit or outcomes | 51 (24.6) |
| Future direction (n = 207): no plan / undecided / considering | 106 (51.2) / 99 (47.8) / 2 (1.0) |

| Adults (N = 211) | n (%) |
| --- | --- |
| Municipal programme implemented / planned / not implemented | 23 (10.9) / 2 (0.9) / 186 (88.2) |
| Implementers (n = 23): target all adults / specific age groups / other | 7 (30.4) / 10 (43.5) / 7 (30.4) |
| Timing: with health check-ups / annually / as needed | 8 (34.8) / 7 (30.4) / 6 (26.1) |
| Method: paper / online / face-to-face / telephone | 20 (87.0) / 5 (21.7) / 5 (21.7) / 2 (8.7) |
| Provider: municipal public health nurses | 20 (87.0) |
| Instrument named (n = 10; categories overlap): PHQ-9 / Kihon Checklist / SDS / K6 / QIDS-J / BDI-II / other | 2 / 3 / 2 / 1 / 1 / 1 / 2 |
| Follow-up: continuous monitoring / community support centre / psychiatric referral pathway / emergency protocol | 15 (65.2) / 13 (56.5) / 5 (21.7) / 2 (8.7) |
| Annual number screened, median (IQR) (n = 20) | 900 (102–1700) |
| Implementers’ issues: staff shortage / engaging targets / high-risk support | 10 (43.5) / 8 (34.8) / 7 (30.4) |
| Non-implementers’ reasons (n = 188): staff shortage | 107 (56.9) |
| Lack of information on effectiveness | 82 (43.6) |
| Insufficient evidence on necessity | 64 (34.0) |
| Budget | 61 (32.4) |
| Difficulty identifying target population | 56 (29.8) |
| Shortage of referral destinations | 44 (23.4) |
| Future direction (n = 188): no plan / undecided / considering | 96 (51.1) / 90 (47.9) / 2 (1.1) |

PHQ-9, Patient Health Questionnaire-9; SDS, Self-rating Depression Scale; K6, Kessler 6; QIDS-J, Japanese version of the Quick Inventory of Depressive Symptomatology; BDI-II, Beck Depression Inventory-II.

**Table S8. Lung cancer screening (N = 211)**

| Item | n (%) |
| --- | --- |
| Lung cancer screening implemented | 207 (98.1) |
| Modality among implementers (n = 207): chest radiography / sputum cytology / CT | 202 (97.6) / 102 (49.3) / 28 (13.5) |
| Package: radiography + sputum / radiography only / radiography + CT / radiography + sputum + CT / CT only | 91 (44.0) / 87 (42.0) / 13 (6.3) / 11 (5.3) / 4 (1.9) |
| Reference standard: MHLW guideline / NCC guideline / JLCS guideline / prefectural / none | 176 (85.0) / 90 (43.5) / 47 (22.7) / 8 (3.9) / 11 (5.3) |
| CT-based screening implemented (gate question) | 33 (15.6) |
| By type: cities / towns / villages | 11/93 (11.8) / 16/98 (16.3) / 6/20 (30.0) |
| CT eligibility (n = 33): age criteria / smoking history / no criteria / individual judgement | 30 (90.9) / 6 (18.2) / 3 (9.1) / 1 (3.0) |
| Age only, without smoking criterion | 25 (75.8) |
| CT implementers’ issues: high cost / ascertaining smoking history / reading capacity | 21 (63.6) / 9 (27.3) / 3 (9.1) |
| Non-implementers’ reasons (n = 178): shortage of providing institutions | 113 (63.5) |
| Budget | 84 (47.2) |
| Shortage of reading physicians | 52 (29.2) |
| Preparation takes time | 42 (23.6) |
| Radiography considered sufficient | 30 (16.9) |
| Information or explanation system needed | 30 (16.9) |
| Insufficient information on guideline revision | 28 (15.7) |
| Difficulty selecting eligible persons | 22 (12.4) |

JLCS, Japan Lung Cancer Society; MHLW, Ministry of Health, Labour and Welfare; NCC, National Cancer Center.

**Table S9. Electrocardiography by check-up stratum (N = 211)**

| Item | Young-adult (<40 y) | Specific Health Check-up (40–74 y) | ≥75 y |
| --- | --- | --- | --- |
| Policy: universal | 72 (34.1) | 120 (56.9) | 94 (44.5) |
| Universal at mass screening only | 1 (0.5) | 7 (3.3) | 4 (1.9) |
| Criteria-based | 13 (6.2) | 23 (10.9) | 19 (9.0) |
| Physician judgement only | 36 (17.1) | 53 (25.1) | 58 (27.5) |
| On examinee request | 14 (6.6) | 3 (1.4) | 13 (6.2) |
| Not provided or unknown | 72 (34.1) | 5 (2.4) | 23 (10.9) |
| Other | 3 (1.4) | 0 | 0 |
| Universal, by type: city / town / village, % | – | 45.2 / 72.4 / 70.0 (P < 0.001) | 35.5 / 54.1 / 60.0 (P = 0.016) |
| Annual ECGs per municipality, median (IQR) [n] | 35 (10–119) [87] | 777 (400–2300) [133] | 500 (184–1726) [111] |
| Total ECGs reported | 15070 | 363255 | 273612 |
| Unit cost, JPY, median (IQR) [n] | 1430 (1202–1500) [58] | 1430 (1300–1600) [101] | 1430 (1300–1630) [89] |
| Annual expenditure, JPY, median (IQR) [n] | 66325 (19500–195000) [56] | 1500000 (645000–4140000) [88] | 770000 (240000–4460000) [76] |
| Perceived burden, among municipalities answering and providing ECG: none | 118/139 (84.9) | 164/186 (88.2) | 156/173 (90.2) |
| Contract price or coordination | 17/139 (12.2) | 10/186 (5.4) | 2/173 (1.2) |
| Administrative or reading workload | 3/139 (2.2) | 9/186 (4.8) | 14/173 (8.1) |

Values are n (%) unless stated.
